# Validating Automated Sentiment Analysis for Chinese Elderly-Care Reviews: SnowNLP Versus RoBERTa Against Star Ratings

**DOI:** 10.64898/2026.12.22.26371303

**Authors:** Iman Rasekh

## Abstract

**Background:** Sentiment classification is the gatekeeper step of online-review mining, yet sentiment tools are rarely validated on the target domain before use. Chinese elderly-care reviews are an especially demanding test bed: the text is colloquial and proxy-authored, illness narratives embed negative medical vocabulary inside grateful reviews, and the skewed star distribution makes the small negative tail the class that matters most. This study aimed to validate two representative Chinese sentiment instruments against star polarity on elderly-care reviews and to characterize where and why each fails.

**Methods:** We applied the SnowNLP naive Bayes classifier and a RoBERTa transformer fine-tuned on Dianping reviews to 616 Dianping reviews of 32 elderly-care facilities in 3 Chinese cities. Star polarity (4–5 stars positive; 1–3 stars negative) served as the reference standard, with a pre-specified agreement target of at least 85%. Analyses comprised agreement, Cohen kappa, class-specific metrics, correlations, a paired McNemar test, a SnowNLP threshold sweep, and a qualitative error analysis of every misclassified review.

**Results:** Both instruments passed the 85% target but were not interchangeable. RoBERTa agreed with star polarity in 98.1% of reviews versus 95.3% for SnowNLP (McNemar test, *P*=.0085; kappa 0.705 vs 0.453). RoBERTa detected all 15 negative reviews (negative recall 100% vs 86.7%) at 55.6% negative precision versus 32.5%, and correlated more strongly with star ratings (Pearson r=0.711 vs 0.523). SnowNLP’s scores saturated at the ceiling, and a threshold sweep could not repair its negative-class misses. The error taxonomy showed qualitatively different failure modes: SnowNLP misread illness narratives, negation, garbled colloquial text, and sarcasm, whereas RoBERTa’s 12 errors concentrated in genuinely mixed or content-free reviews, indicating star–text divergence rather than model failure.

**Conclusions:** For Chinese elderly-care reviews, the domain-fine-tuned RoBERTa model is the trustworthy instrument, particularly for detecting the negative reviews that drive monitoring and early-warning applications; SnowNLP is acceptable only for coarse aggregate trends. Because overall agreement conceals minority-class fragility, researchers should validate sentiment tools on the target domain and inspect errors before downstream use.

## Background

Automated text mining of online reviews has become a standard approach for studying consumer experience in service industries, including health care and long-term care [1–5]. Regardless of the downstream goal—extracting quality topics, scoring facilities, or generating monitoring alerts—every such pipeline passes through a single gatekeeper step: classifying the sentiment of each review. If the sentiment instrument systematically misreads the text, the error does not remain local; it propagates into sentiment-stratified topic counts, facility-level quality scores, and any alert built on the share of negative reviews. Sentiment classification is therefore best understood as a measurement instrument, and like any measurement instrument it must be validated on the target domain before its outputs are interpreted. Validation is a prerequisite for credible review mining, not an afterthought.

Chinese-language reviews of elderly-care facilities constitute a particularly demanding test bed for sentiment tools. Chinese orthography has no explicit word boundaries, so lexical cues must be recovered through segmentation or character-level modeling. Negation markers reverse the polarity of the words they modify (不干净, “not clean,” contains the positive word 干净, “clean”), and colloquial or dialect-influenced phrasing—sometimes further distorted by speech-to-text input—departs sharply from the text on which generic classifiers are trained.

Sarcasm and concessive constructions (“the environment is fine, but …”) place positive and negative evaluation in the same sentence. Elderly-care reviews add domain-specific complications: reviewers are predominantly adult children writing as proxies for residents [3], and families routinely narrate cancer, disability, and incontinence—lexically negative content—inside reviews whose overall stance is grateful. Finally, star-rating distributions on consumer platforms are strongly J-shaped [1,6]: with the overwhelming majority of reviews positive, the small negative tail carries most of the information relevant for quality discrimination, so classifier performance on the minority class matters more than aggregate accuracy.

Researchers choosing a sentiment tool for Chinese text face a wide spectrum. At one end sit lightweight lexicon and naive Bayes tools such as SnowNLP [9], which are free, fast, require no graphics processing unit (GPU), and consequently see wide use in Chinese-language health and social-media research. At the other end sit pretrained transformer encoders such as bidirectional encoder representations from transformers (BERT) [10] and the robustly optimized BERT pretraining approach (RoBERTa) [11], which can be fine-tuned on domain-matched text and distributed through libraries such as Hugging Face Transformers [12]; a RoBERTa model fine-tuned on Dianping reviews matches the platform and register of elderly-care review text but carries a heavier computational footprint. In practice, the choice between these options is frequently made by convenience rather than by evidence.

Review platforms offer an underexploited validation opportunity. Because each review is attached to a star rating, platforms provide polarity reference labels at scale at no annotation cost. The star rating is admittedly a proxy for text sentiment rather than a gold standard— mixed reviews pair generous stars with critical text—but it reflects the reviewer’s own summary judgment and has been used as a validation reference in prior review-mining work [2,5]. Prior studies have established the value of review corpora in adjacent settings: analyses of Chinese physician-review platforms [1,2], Yelp reviews of US hospitals [5], Yelp reviews of US nursing homes [3,4], and Dianping reviews of Shanghai hospitals [8]. None, however, validated a sentiment instrument against star polarity before using it.

This reveals a specific methodological gap. Published review-mining studies in Chinese health and elderly care typically apply a sentiment tool without reporting how well that tool performs on the target domain, and error analysis—which reviews fool the instrument, and why—is almost never reported. Yet reviewer behavior and review language are platform-specific [7], online raters are a self-selected vocal minority whose composition differs across settings [6], and a tool that performs well on restaurant or physician reviews cannot be assumed to transfer to proxy-authored, illness-laden elderly-care narratives.

This study therefore asks one focused research question: does the sentiment expressed in the text of Chinese elderly-care reviews match the star rating attached to the review, which of two representative tools—a SnowNLP naive Bayes classifier and a Dianping-fine-tuned RoBERTa transformer—agrees better with star polarity, and where and why does each fail? The study makes four contributions. First, it provides, to our knowledge, the first head-to-head validation of two widely used Chinese sentiment instruments on elderly-care reviews: RoBERTa agreed with star polarity in 98.1% of 616 reviews versus 95.3% for SnowNLP, with Cohen kappa of 0.705 versus 0.453, and the difference was statistically significant (McNemar test, *P*=.0085).

Second, it quantifies minority-class performance, showing that RoBERTa detected all 15 negative reviews (negative-class recall 100%) whereas SnowNLP missed 2 (recall 86.7%). Third, it derives a qualitative error taxonomy from full reading of every misclassified review, explaining the characteristic failure modes of each instrument and translating them into practical guidance for tool selection. Fourth, it releases de-identified data and analysis code to support independent reproduction. The corpus analyzed here is shared with the companion paper [18], which examines topic structure and monitoring feasibility on the same data; the present paper treats validation itself as the object of study and reports no topic-modeling or monitoring results.

The remainder of this paper is organized as follows. The Methods section describes the study design, data source, sentiment instruments, reference standard, evaluation metrics, and error-analysis protocol. The Results section reports agreement, class-specific performance, correlations, the paired comparison, threshold sensitivity, and the error taxonomy. The Discussion section interprets the findings, derives practical guidance, and states limitations, and the final section concludes.

## Methods

### Study Design

This was a standalone methodological validation study. Two automated sentiment instruments were applied to a corpus of Chinese elderly-care reviews and evaluated against the polarity implied by each review’s star rating. An acceptance target of at least 85% binary agreement with star polarity was specified before any analysis was run; all classification thresholds, the polarity dichotomization, random seeds, and resampling parameters were likewise fixed in advance, so that no analytic decision was tuned to observed results. The study is reported as a pilot-scale validation; scaling decisions and human-annotation substudies are explicitly deferred and stated as such.

### Data Source and Collection

Reviews were drawn from Dianping, the largest local-services review platform in China, which maintains dedicated elderly-care categories: 养老院 (nursing homes), 老年公寓 (senior apartments), and 老年活动中心 (senior activity centers). The sampling frame comprised all facilities listed in these categories in 3 cities chosen to span city tiers: Shanghai, Changsha, and Changde. The analytic corpus consisted of 616 reviews of 32 of the 33 listed facilities—Shanghai contributed 466 reviews across 20 facilities, Changsha 143 reviews across 11 facilities, and Changde 7 reviews from 1 facility—posted between September 2017 and September 2026 and written by 531 distinct anonymized reviewers.

All data were gathered in one manual collection wave during September 2026. Working under a dedicated research account, the author browsed publicly accessible listing pages in an ordinary web browser and transferred the review text, star ratings, and posting dates shown in screenshots into structured records by hand. Collection was entirely manual: no scraping or crawling software was run, no captcha challenges were answered, and the obfuscated rendering the platform applies to certain fields was left undecoded, so any field not plainly visible on the page was recorded as missing. At the point of transcription—before any analysis file existed—reviewer usernames were substituted with salted-hash pseudonyms, ensuring that no direct identifier ever entered the research environment. Collection was confined to publicly visible pages, with anonymization applied at the moment of transcription, a design consistent with exemption criteria for minimal-risk research on public data. These procedures follow the Personal Information Protection Law (PIPL) of the People’s Republic of China and constitute a limited, non-substitutive research use of publicly visible content. The study protocol was reviewed and approved by the Biomedical Ethics Committee of Hunan University of Arts and Science (protocol JSDX-2026-GJXY-001, approved on October 8, 2026), which granted a waiver of individual informed consent for the research use of publicly available, anonymized review data.

### Sentiment Instruments

Two instruments spanning the tool spectrum were applied to every review.

The baseline instrument was the naive Bayes classifier shipped with SnowNLP, a widely used open-source Chinese natural language processing library [9]. For every review, SnowNLP produces a score between 0 and 1 expressing how positive it judges the text to be; a review was classified as positive when this score reached the library’s default decision threshold of 0.5.

SnowNLP requires no specialized hardware and runs in seconds on a standard central processing unit (CPU), making it the reproducible low-resource baseline that a researcher without GPU access would most plausibly choose.

The primary instrument was a RoBERTa-base transformer [11] fine-tuned on Dianping review text (model identifier uer/roberta-base-finetuned-dianping-chinese), accessed through the Hugging Face Transformers library [12]. This model was selected because its fine-tuning data come from the same review platform as the study corpus and therefore share its vocabulary and informal register—a property that matters because review language is known to be platform-specific [7]. For each review the model assigns one of two sentiment labels together with a confidence value; to make its output directly comparable with the SnowNLP score and with star ratings, we used the probability it assigns to the positive class as a continuous score in [0,1]. The model accepts at most 512 tokens per input, so the few longer reviews were truncated to fit this window. Inference ran on a CPU after a one-time model download of approximately 400 MB, so the primary instrument, like the baseline, requires no GPU.

### Reference Standard

The reference standard was the polarity implied by each reviewer’s own star rating: reviews of 4–5 stars were coded positive (n=601) and reviews of 1–3 stars were coded negative (n=15). The 2 reviews carrying 3 stars were retained in the negative class rather than excluded, preserving a conservative, fully enumerated reference set; because they are few, their placement cannot materially alter the estimates. Star polarity is acknowledged to be a noisy proxy for text sentiment: mixed reviews exist in which critical text accompanies generous stars, and such cases are expected to appear as classifier “errors” even when the classifier has read the text correctly. This known imperfection of the reference standard is a primary motivation for the qualitative error analysis (see the Error Analysis Protocol subsection), which distinguishes genuine misreading of text from star–text divergence.

### Evaluation Metrics

Instrument performance was quantified as follows. Overall binary agreement with star polarity was computed for each instrument, together with Cohen kappa [13] to adjust for chance agreement under the extreme class imbalance. Per-class precision, recall, and F1 were reported for both the positive and the negative class, since minority-class behavior is the property of practical interest. As continuous measures, each instrument’s positivity score was correlated with the integer star rating using Pearson and Spearman coefficients at the review level (N=616) and, after averaging within facilities, at the facility level (N=32). The head-to-head comparison of the two instruments used the McNemar paired test [14] with continuity correction on the discordant pairs. Bootstrap 95% confidence intervals (10,000 resamples, random seed 100) were computed for agreement and the agreement difference. Because the SnowNLP default threshold is arbitrary, a pre-specified decision-threshold sweep over 0.30–0.70 characterized the sensitivity of its performance to threshold choice. Two-sided *P*<.05 was considered statistically significant.

### Error Analysis Protocol

Every review misclassified by either instrument was read in full and coded into a category set derived inductively: categories were defined after reading the errors, not before, so that the taxonomy reflects observed failure modes rather than prior hypotheses. Error direction (false positive versus false negative relative to star polarity) was recorded separately for each instrument, because the two directions carry different consequences for downstream use. To test whether failures concentrate in particular review types, error rates were stratified by review-length band (<31, 31–60, 61–120, and >120 characters). Representative misclassified reviews are quoted in Chinese with English translation, identified by anonymized review identifier. Error coding was performed by a single coder; formal two-coder reliability assessment is deferred to the full-scale study and stated as a limitation.

### Software and Reproducibility

Analyses were conducted in Python 3.10/3.11 using pandas, numpy, scipy, scikit-learn, statsmodels, and matplotlib, with SnowNLP and the Hugging Face Transformers library as the sentiment instrument implementations. All random seeds and thresholds were fixed as described above. The analysis code and the de-identified analysis dataset—in which reviewer identifiers and facility names appear only as salted hashes—are available from the corresponding author on reasonable request to permit exact reproduction and reimplementation. Generative AI assistance (Kimi, Moonshot AI) was used for data-transcription support, code debugging, and language polishing; the author reviewed and verified all AI-assisted outputs and takes full responsibility for the content of this publication.

## Results

### Sample and Polarity Distribution

The analytic corpus comprised 616 reviews of 32 of the 33 listed residential elderly-care facilities (20 in Shanghai, 11 in Changsha, and 1 in Changde), contributed by 531 unique reviewers. Most reviews originated from Shanghai (466/616, 75.6%), followed by Changsha (143/616, 23.2%) and Changde (7/616, 1.1%). Table 1 summarizes the sample structure and the polarity distribution used to construct the reference standard.

**Table 1.**
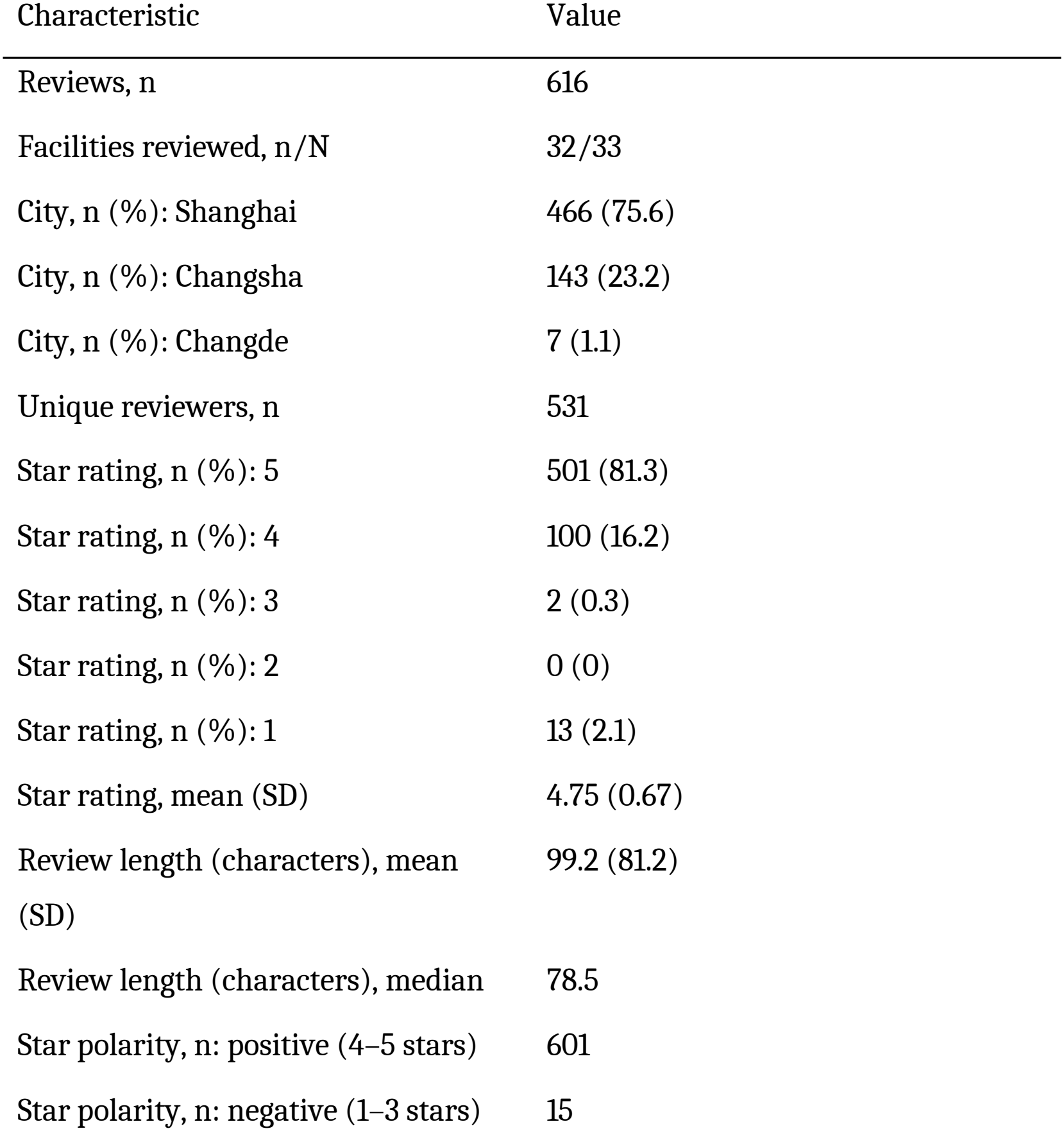
Descriptive statistics of the review corpus (N=616).

| Characteristic | Value |
|---|---|
| Reviews, n | 616 |
| Facilities reviewed, n/N | 32/33 |
| City, n (%): Shanghai | 466 (75.6) |
| City, n (%): Changsha | 143 (23.2) |
| City, n (%): Changde | 7 (1.1) |
| Unique reviewers, n | 531 |
| Star rating, n (%): 5 | 501 (81.3) |
| Star rating, n (%): 4 | 100 (16.2) |
| Star rating, n (%): 3 | 2 (0.3) |
| Star rating, n (%): 2 | 0 (0) |
| Star rating, n (%): 1 | 13 (2.1) |
| Star rating, mean (SD) | 4.75 (0.67) |
| Review length (characters), mean (SD) | 99.2 (81.2) |
| Review length (characters), median | 78.5 |
| Star polarity, n: positive (4–5 stars) | 601 |
| Star polarity, n: negative (1–3 stars) | 15 |

The defining feature of this corpus is its extreme class imbalance: 97.6% (601/616) of reviews were positive by star polarity, leaving a negative class of only 15 reviews, including the 2 three-star reviews that were retained in the negative class. This distribution is typical of consumer review platforms but has a critical methodological consequence. A classifier that labeled every review as positive would still achieve 97.6% raw agreement, so headline accuracy is nearly uninformative here; a tool can appear excellent overall while failing entirely on the negative class, which is precisely the class that matters for quality monitoring and early-warning applications. We therefore foreground class-specific metrics (negative-class precision and recall), chance-corrected agreement (Cohen kappa), and correlation-based analyses alongside raw agreement throughout this section. The strong positive skew (mean 4.75 stars, SD 0.67) and the predominance of short texts (median 78.5 characters) also shape the error patterns examined in the Error Analysis subsection.

### Classification Agreement and Class-Specific Performance

Figure 1 shows both confusion matrices as heatmaps, and Table 2 presents the corresponding cell counts with star polarity as the reference standard.

**Figure 1.** Confusion-matrix heatmaps for RoBERTa and SnowNLP against star polarity (N=616 reviews).

**Table 2.** Confusion matrices of predicted sentiment versus star polarity (N=616).

| Star polarity (reference) | Predicted | RoBERTa, n | SnowNLP, n |
|---|---|---|---|
| Positive (4–5 stars) | Positive | **589** | 574 |
| Positive (4–5 stars) | Negative | **12** | 27 |
| Negative (1–3 stars) | Positive | **0** | 2 |
| Negative (1–3 stars) | Negative | **15** | 13 |

(Bold indicates the better value in each row.)

RoBERTa made 12 errors in total, all in the same direction—positive-star reviews classified as negative—whereas SnowNLP made 29 errors, comprising 27 such false negatives plus 2 false positives, the latter being genuinely negative reviews scored as positive. The asymmetry in the bottom row of Table 2 is the most consequential finding for applied use: RoBERTa assigned every one of the 15 negative-star reviews to the negative class, while SnowNLP let 2 of them through undetected. In a monitoring context, a false positive of this kind is the costliest possible error, because it converts a genuine warning signal into silence. Conversely, RoBERTa’s errors never masked a negative review; they only flagged some positive-star reviews as negative, a failure mode that invites human review rather than suppressing it.

Table 3 reports the full metric profile for both tools, including the pre-specified 85% agreement target.

**Table 3.** Classification performance against star polarity.

| Metric | RoBERTa | SnowNLP |
|---|---|---|
| Agreement, % (95% CI) | **98.1 (96.9–99.0)** | 95.3 (93.5–96.9) |
| Cohen kappa | **0.705** | 0.453 |
| Negative-class precision, % | **55.6** | 32.5 |
| Negative-class recall, % | **100** | 86.7 |
| Negative-class F1 | **0.714** | 0.473 |
| Positive-class precision, % | **100** | 99.7 |
| Positive-class recall, % | **98.0** | 95.5 |
| Positive-class F1 | **0.990** | 0.975 |

(Bold indicates the better value in each row. CI: confidence interval.)

Both tools exceeded the pre-specified 85% agreement target—RoBERTa at 98.1% (604/616; 95% CI 96.9–99.0) and SnowNLP at 95.3% (587/616; 95% CI 93.5–96.9)—yet the class-specific rows reveal that the 2.8–percentage-point headline gap understates the practical difference. Chance-corrected agreement diverged sharply (kappa 0.705 vs 0.453, corresponding to substantial versus only moderate agreement by conventional benchmarks), because kappa, unlike raw agreement, is sensitive to performance on the rare class. RoBERTa achieved perfect negative-class recall (100%) with 55.6% negative-class precision, meaning that roughly 1 in 2 of its negative flags corresponded to a genuinely negative-star review. SnowNLP missed 2 of the 15 negative reviews (recall 86.7%) and, more strikingly, two-thirds of its negative flags were false alarms (precision 32.5%). For monitoring or early-warning use, where negative recall and precision dominate the cost function, RoBERTa is the clearly preferable instrument on every class-specific measure.

### Correlation With Star Ratings

Treating the tools’ continuous positivity probabilities as scores, review-level correlation with star ratings was moderate to strong for RoBERTa (Pearson r=0.711; Spearman rho=0.283) and weaker for SnowNLP (Pearson r=0.523; Spearman rho=0.189; all P<.001, N=616). At the facility level (N=32; facility means), the pattern was preserved at higher magnitude: RoBERTa r=0.857 and rho=0.794 versus SnowNLP r=0.591 and rho=0.548. Figure 2 shows the score-by-star boxplots, and Table 4 reports the median score within each star level.

**Figure 2.** Distribution of tool positivity scores by star rating (boxplots; dashed line = 0.5 decision cut-off).

**Table 4.** Median positivity score by star rating.

| Star rating | Reviews, n | RoBERTa median | SnowNLP median |
|---|---|---|---|
| 1 | 13 | **0.004** | 0.006 |
| 3 | 2 | **0.180** | 0.500 |
| 4 | 100 | **0.910** | 0.998 |
| 5 | 501 | **0.962** | 1.000 |

(Bold indicates the value that better preserves ordinal separation between adjacent star levels.)

Table 4 exposes a structural weakness of SnowNLP that agreement statistics cannot show: ceiling saturation. Its median score was 0.998 at 4 stars and 1.000 at 5 stars, meaning the tool is essentially incapable of distinguishing “good” from “excellent”—a serious limitation if scores are to be trended over time or compared across facilities, because most of the actionable variation in this domain lives in the upper half of the scale. RoBERTa’s medians (0.910 at 4 stars, 0.962 at 5 stars) preserve visible gradation. Both tools decisively separated 1-star reviews (medians 0.004 and 0.006), but they diverged at the ambiguous middle: the two 3-star reviews scored a median of 0.500 on SnowNLP—exactly at its decision boundary, consistent with genuinely mixed text—versus 0.180 on RoBERTa. The pronounced attenuation of Spearman rho relative to Pearson r for both tools is an expected consequence of the top-loaded scale: with 81.3% of observations tied at 5 stars, rank-based correlation is structurally compressed and should not be read as contradicting the Pearson result. The stronger facility-level correlations reflect aggregation averaging away idiosyncratic review noise.

### Head-to-Head Paired Comparison

Because both tools scored the same 616 reviews, their agreement difference could be tested in a paired design. The tools were jointly correct on 577 reviews and jointly wrong on 2. Of the 37 discordant pairs, RoBERTa alone was correct on 27 and SnowNLP alone on 10; McNemar’s test with continuity correction confirmed the asymmetry (chi-square=6.92; P=.0085). A bootstrap over review-level resamples placed the agreement difference at 2.76 percentage points (95% CI 0.8–4.7), an interval that excludes zero. RoBERTa’s advantage is therefore statistically significant rather than sampling noise, although its width (as little as 0.8 points) indicates that the magnitude of the overall-agreement gap is modest; the practically decisive differences lie in the negative class (see the Classification Agreement and Class-Specific Performance subsection) and in error composition (see the Error Analysis subsection).

### Decision-Threshold Sensitivity (SnowNLP)

To test whether SnowNLP’s shortfall was a calibration problem, we swept its decision threshold from 0.30 to 0.70 (Figure 3). Agreement peaked at 96.4% at a threshold of 0.30, versus 95.3% at the default 0.50—a real but marginal gain. Critically, negative-class recall remained fixed at approximately 87% across the entire sweep, and negative-class precision never exceeded 39.4%.

**Figure 3.** SnowNLP agreement and negative-class recall across decision thresholds 0.30–0.70 (default 0.50 and best 0.30 marked).

The insensitivity of negative recall to threshold movement indicates that SnowNLP’s failures are structural rather than a matter of calibration: the reviews it misses are not borderline cases sitting just below the boundary but are assigned confidently wrong scores, so no operating point on the sweep can rescue them. Lowering the threshold from 0.50 to 0.30 reclassifies borderline positive-text reviews as positive, so agreement rises from 95.3% to 96.4% and false-negative errors on positive-star reviews fall; because the tool then flags fewer reviews as negative overall, false alarms on the negative class also decrease and negative-class precision improves from 32.5% to 39.4%. The gain is therefore real but one-sided: the 2 missed negative reviews remain missed at every threshold, leaving negative recall flat at 86.7% across the sweep—no threshold setting rescues negative detection. The Error Analysis subsection examines why.

### Error Analysis

Every misclassified review was read in full and coded into an inductively derived taxonomy (Figure 4, Table 5). The two tools failed in fundamentally different ways.

**Figure 4.** Error-taxonomy counts by tool (RoBERTa: 12 errors; SnowNLP: 29 errors).

**Table 5.**
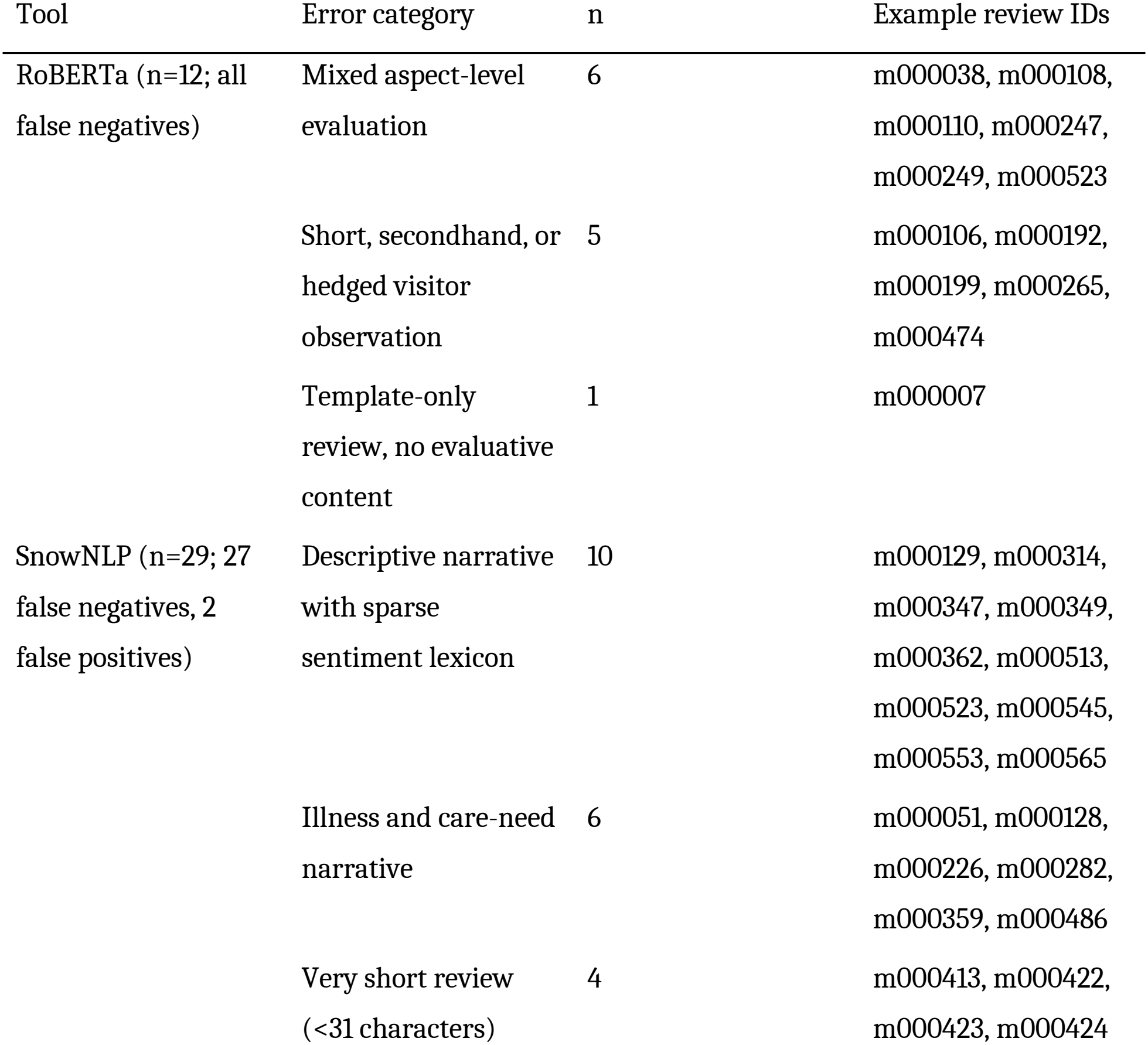
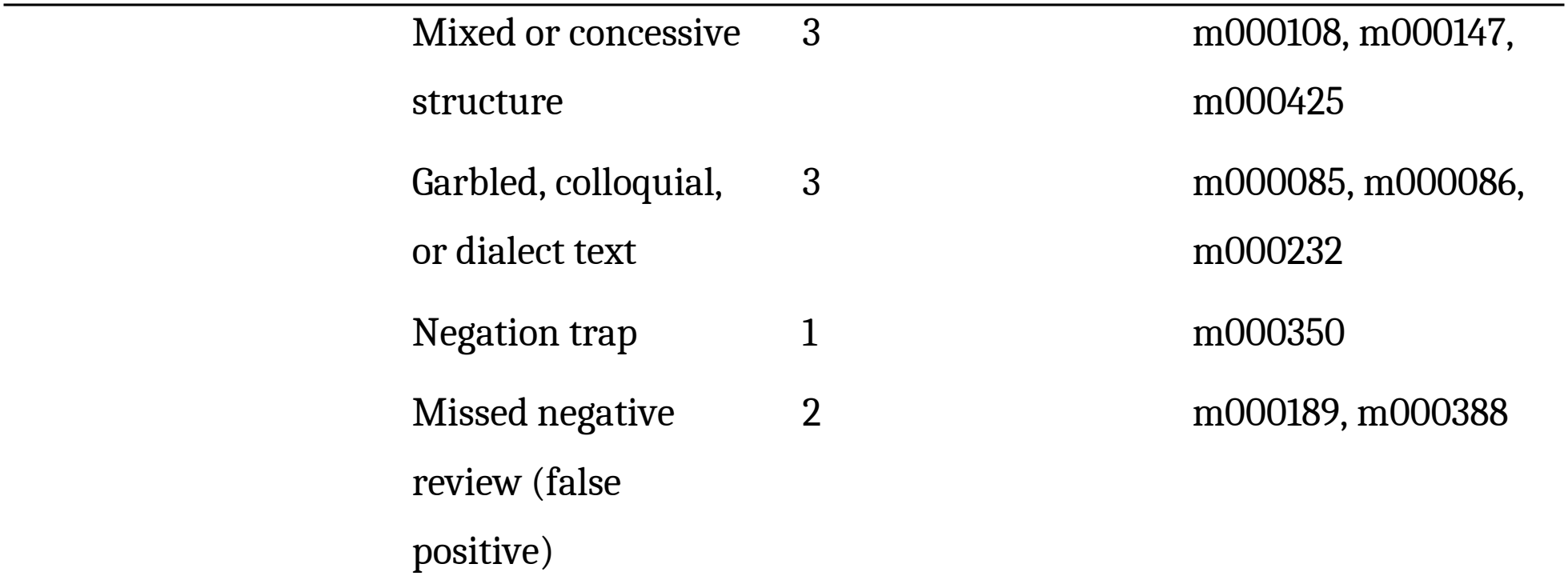
Error taxonomy with counts and example review IDs.

All 12 RoBERTa errors were false negatives: reviews with positive stars whose text the model scored as negative. Close reading suggests that most of these are better understood as star–text divergence than as model failure. The largest category, mixed aspect-level evaluation (n=6), comprises reviews in which genuine praise coexists with concrete complaints. In m000249 (4 stars), the reviewer details pricing and value criticisms—“性价比均不高(应该是餐饮外包)预制菜为主,味道很难评” (“value for money was not high [the catering was probably outsourced]; mostly pre-made dishes, the taste hard to judge”)—yet still awarded 4 stars. The text arguably is critical; the star rating is generous. Similarly, short or secondhand visitor observations (n=5) offer thin evidence, as in m000474 (4 stars): “外观看下还不错,里面没有进去” (“it looked all right from the outside; I did not go in”). The single template-only error (m000007) contained nothing but the platform’s structured headers—“服务特色:吃住条件:护理配备:” (“Service features: dining and accommodation: staffing:”)—with no evaluative content whatsoever, so any classification is arbitrary.

SnowNLP’s 29 errors, by contrast, are predominantly instrument failures—systematic misreadings of text whose sentiment a human reader finds unambiguous. Its single largest category, descriptive narratives with sparse sentiment words (n=10), reflects the naive Bayes model’s dependence on explicit evaluative vocabulary; notably, one such review (m000349) was discovered during coding to have been written by a facility employee, an authenticity caveat we return to in the Discussion. The illness and care-need category (n=6) is the most consequential failure mode in this domain: in m000282 (5 stars), a daughter describes her father’s terminal cancer and incontinence care—“爸爸癌症晚期,失去自理能力” (“my father had late-stage cancer and had lost the ability to care for himself”)—inside an emphatically grateful review ending “挑这里,真的没错” (“choosing this place was truly the right decision”). Naive Bayes counts the heavy negative medical lexicon and scores the review 0.286, blind to the gratitude that frames it. The negation trap (n=1) shows the same lexical blindness in miniature: m000350 (5 stars) praises staff who “从不推诿” (“never shirk responsibility”), a positive statement built on a negation word, and scored 0.225. Garbled or dialect-heavy text (n=3) defeated the tokenizer outright.

Most serious for applied use are the 2 false positives—genuinely negative reviews that SnowNLP scored as positive and that no threshold adjustment recovers. In m000388 (1 star; SnowNLP score 0.836), a son complains that his postoperative father’s call bell was ignored, using a sarcastic contrast: “精神饱满的进去萎靡不振的出来” (“he went in full of spirit and came out listless”). The positive phrase “full of spirit” apparently outweighs the surrounding condemnation for a bag-of-words model. In m000189 (3 stars; SnowNLP score 1.000), a long, warm description of the facility defers criticism to the final sentence—“毕竟住这里,还是要花五位数的费用” (“after all, living here still costs a five-figure sum”)—and the cumulative positive lexicon swamps the concluding reservation.

Error rates by length band further separated the tools. For reviews under 31 characters the error rate was identical (5.4% each; n=74); RoBERTa then achieved 0% (31–60 characters; n=153), 0.9% (61–120; n=221), and 3.6% (>120; n=168), versus SnowNLP’s 3.9%, 3.2%, and 7.1%. RoBERTa’s errors were distributed across 8 facilities with at most 3 per facility, arguing against facility-level systematic bias such as facility-specific jargon. Overall, RoBERTa’s failures are concentrated where the reference standard itself is ambiguous—mixed, hedged, or content-free text with generous stars—whereas SnowNLP’s failures recur on well-defined linguistic phenomena (illness narratives, negation, sarcasm, dialect) that are pervasive in elderly-care reviews. This difference in error composition, not the 2.76–percentage-point agreement gap, is the strongest evidence for preferring RoBERTa in this domain.

## Discussion

### Principal Findings

This study asked whether the sentiment expressed in the text of Chinese elderly-care reviews matches the star rating attached to each review, which of two representative instruments agrees better, and where each fails. The direct answer is affirmative for both tools: against star polarity, the Dianping-fine-tuned RoBERTa transformer reached 98.1% agreement and the SnowNLP naive Bayes classifier reached 95.3%, each clearing the 85% target fixed before analysis. The paired difference, though modest in absolute size (2.76 percentage points), was statistically significant (McNemar test, *P*=.0085). Read at the level of headline agreement alone, the two instruments would appear nearly interchangeable; the central finding of this study is that they are not.

Three deeper results separate them. First, chance-corrected agreement diverged far more than raw agreement (Cohen kappa 0.705 vs 0.453), because kappa is sensitive to the rare class that raw accuracy ignores. Second, only the fine-tuned transformer proved trustworthy on the negative tail: it detected all 15 negative reviews (recall 100%) at 55.6% negative precision, whereas SnowNLP missed 2 negative reviews (recall 86.7%) and produced false alarms in two-thirds of its negative flags (precision 32.5%). Third, only RoBERTa yields a graded measurement scale: SnowNLP’s scores saturate at the ceiling (median 0.998 at 4 stars versus 1.000 at 5 stars), erasing precisely the upper-range variation that dominates this domain. SnowNLP is therefore acceptable, at most, for coarse aggregate trend description, while RoBERTa is the defensible instrument for both classification and scoring of user-generated content (UGC) in this setting.

### Why the Tools Fail Where They Fail

The error taxonomy suggests that the two instruments fail for different kinds of reasons, and the difference is informative. SnowNLP’s errors are predominantly architectural. A naive Bayes model scores a document by counting weighted lexical evidence under a conditional-independence assumption, so it cannot represent the evaluative frame that surrounds the words it counts. This explains its most consequential failure mode in elderly-care text: illness and care-need narratives, in which families describe cancer, disability, or incontinence inside reviews whose stance is grateful. The model tallies the heavy medical lexicon as negative evidence regardless of the framing, and no amount of threshold adjustment can repair such errors, as the threshold sweep demonstrated—the reviews SnowNLP misses are confidently, not marginally, misscored. The same lexical blindness accounts for the negation trap (a positive statement built on a negation word), for the garbled colloquial and dialect text that defeated segmentation outright, and for the sarcastic 1-star complaint whose positive phrase was counted while the surrounding condemnation was not.

RoBERTa’s 12 errors are qualitatively different. All were false negatives, and close reading placed most of them in reviews that are genuinely mixed at the aspect level—concrete criticism of food, price, or staffing alongside an overall positive judgment—or in short, secondhand, hedged, or template reviews carrying little evaluative signal at all. In these cases the star rating is generous while the text really is critical: a property of the data rather than a misreading by the model. The implication cuts both ways. A sentiment instrument that reads text correctly will disagree with stars precisely in such reviews, so agreement with star polarity is an upper-bound criterion rather than a perfect gold standard, and RoBERTa’s measured 98.1% likely understates its accuracy as a reader of text. Conversely, the same observation cautions that star-validated agreement certifies polarity, not aspect-level nuance.

### Practical Guidance for Researchers

These findings translate into concrete decision rules for researchers mining Chinese care or health reviews. First, for any use in which the negative class matters—monitoring, early warning, complaint triage, or quality discrimination—the fine-tuned transformer should be the default; its CPU inference cost is modest, so hardware alone does not justify the weaker tool.

Second, if SnowNLP must be used, the decision threshold should be lowered toward 0.3 and every predicted negative hand-checked, because roughly two-thirds of its negative flags were false alarms even at the favorable operating point. Third, SnowNLP score differences should never be used to compare 4-star against 5-star reviews or to trend well-rated facilities, because ceiling saturation makes such comparisons meaningless. Fourth, investigators should report class-specific precision and recall alongside overall agreement, since a 95% headline can conceal a fragile minority class. Fifth, an error analysis should precede any downstream use, because it is the error taxonomy, not the agreement figure, that reveals whether an instrument’s failures are tolerable for the intended application.

### Comparison With Prior Work

The agreement levels observed here compare favorably with prior validations of review-derived signals in health settings. Greaves et al [16] reported moderate correlations between web ratings and formal patient-experience survey measures in the English NHS, and Ranard et al [5] established that Yelp hospital reviews capture experiential domains beyond formal surveys; both validated reviews against external instruments rather than validating a sentiment tool against the review itself. Closer to the present design, Huo et al [8] classified Dianping hospital-review content at 92.05% accuracy. The 98.1% agreement of the domain-fine-tuned RoBERTa model sits above that figure, plausibly because its fine-tuning corpus matches the platform and register of the target text—a mechanism consistent with evidence that review language is platform-specific [7]—and because the present reference standard is the reviewer’s own summary judgment. The error taxonomy also extends a finding of Zhang et al [15], who showed that negative reviews constitute an especially information-rich source for quality management: this study adds that the negative class is exactly where simple instruments fail, so the informational value of negative reviews and the difficulty of detecting them automatically must be managed together. Finally, the nursing-home review literature [3,4] predates routine use of automated sentiment tools and depended on hand-coding of only a few hundred US reviews; the present results supply the validated, domain-matched instrument this line of work has lacked, and the downstream analyses it enables are reported in a companion study [18].

### Limitations

Several limitations qualify these findings. First, star polarity is a noisy reference standard: mixed reviews mean that some recorded “errors,” particularly RoBERTa’s, are arguably correct readings of critical text, so the reported agreement figures should be read as lower bounds on text-reading accuracy. Second, the negative class is small (n=15), which widens confidence intervals around negative precision and recall; the 2 three-star reviews are genuinely ambiguous in polarity, although their weight in the estimates is negligible. Third, the corpus derives from a single platform in 3 cities, with Shanghai contributing 75.6% of reviews, so the absolute agreement figures should not be assumed to transfer to other platforms or regions.

Fourth, error coding was performed by a single coder, with two-coder reliability assessment deferred, and validation against a human-labeled gold subsample—which would directly separate star–text divergence from genuine model error—is deferred to the full-scale study. Fifth, the error analysis surfaced one 5-star review (m000349) that appeared to be written by a facility employee, a reminder that authenticity screening and sentiment validation are separate problems: a sentiment tool can read an inauthentic review perfectly. Finally, SnowNLP was tested at default settings; a naive Bayes model retrained on domain-matched text might close part of the observed gap, and the present results characterize the off-the-shelf tool that researchers actually deploy, not the ceiling of the approach.

## Conclusions

Both instruments passed the pre-specified 85% agreement bar against star polarity, but the headline figures conceal a decisive difference: they are not interchangeable instruments. For Chinese elderly-care reviews, the Dianping-fine-tuned RoBERTa transformer is the trustworthy tool, achieving 98.1% agreement with star polarity, Cohen kappa of 0.705, 100% recall on the negative class, and continuous scores that preserve gradation between adjacent star levels. SnowNLP’s 95.3% headline hides a fragile negative class—2 of 15 negative reviews missed and two-thirds of its negative flags false—together with ceiling-saturated scores that cannot distinguish “good” from “excellent.” The reusable contribution of this study is its error taxonomy. SnowNLP fails on illness narratives, concessive structure, garbled colloquial text, and negation, for architectural reasons that no threshold adjustment repairs; RoBERTa’s residual errors concentrate in genuinely mixed or content-free reviews where the star rating itself is an imperfect reference. The practical lesson generalizes beyond these 2 tools: researchers mining Chinese review platforms should validate their sentiment instrument on the target domain, inspect its failures, and report class-specific metrics before drawing substantive conclusions from its output. Future work will extend this validation along four lines: a human-labeled gold subsample to separate star–text divergence from model error; a larger negative class drawn from additional cities and platforms; aspect-based sentiment models that resolve the mixed reviews both tools find difficult; and domain retraining of the naive Bayes baseline to test how much of the gap is architecture and how much is training data.

## Data Availability

The de-identified analysis dataset and the full Python analysis code produced in the present study are available upon reasonable request to the corresponding author.

## Abbreviations

BERT: bidirectional encoder representations from transformers
CI: confidence interval
CPU: central processing unit
GPU: graphics processing unit
IRB: institutional review board
NLP: natural language processing
PIPL: Personal Information Protection Law of the People’s Republic of China
RoBERTa: robustly optimized bidirectional encoder representations from transformers pretraining approach
UGC: user-generated content

## Declarations

### Ethics approval and consent to participate

The study protocol was reviewed and approved by the Biomedical Ethics Committee of Hunan University of Arts and Science (protocol JSDX-2026-GJXY-001, approved on October 8, 2026), which granted a waiver of individual informed consent for the research use of publicly available, anonymized review data. The study was conducted in accordance with the Personal Information Protection Law (PIPL) of the People’s Republic of China.

### Consent for publication

Not applicable.

### Availability of data and materials

The datasets used and/or analysed during the current study are available from the corresponding author on reasonable request. The dataset is compliant with the Personal Information Protection Law (PIPL) of the People’s Republic of China [17]: reviewer usernames and facility names appear only as salted-hash pseudonyms, and no direct identifiers are released. Raw review text is not redistributed at scale; short excerpts quoted in the paper are reproduced for methodological illustration only. The full Python analysis code is likewise available from the corresponding author on reasonable request.

### Authors’ contributions

IR is the sole author and was responsible for all aspects of the study, from conceptualization and data collection through analysis and writing—review and editing. The author read and approved the final manuscript.

## Acknowledgements

The author thanks the Biomedical Ethics Committee of Hunan University of Arts and Science for its timely review of the study protocol. Generative AI assistance (Kimi, Moonshot AI) was used for data-transcription support, code debugging, and language polishing, as documented in the Methods section; the author reviewed and verified all AI-assisted outputs and takes full responsibility for the content of this publication.

